# Auditory ERP components and symptoms of Complex PTSD in Peruvian women: An exploratory EEG study

**DOI:** 10.64898/2026.12.30.26371761

**Authors:** Sareli Gibaja, Daniel Falcón, Emilia Gyr, Alanise Dolly, Francisco Morote, Renato Paredes

**Author notes:** Corresponding author: *Email address:* (Renato Paredes).

## Abstract

Complex post-traumatic stress disorder (cPTSD) combines core PTSD symptoms with disturbances in self-organization (DSO), but its electrophysiological correlates remain understudied, especially in women from non-WEIRD populations. In this exploratory study, we examined how PTSD and DSO symptoms relate to auditory event-related potentials (N100 and P300) in unmedicated adult Peruvian women (*n* = 30) recruited from university and community settings. Participants completed the Spanish International Trauma Questionnaire (ITQ) and a two-tone neutral auditory oddball task while electroencephalography (EEG) was recorded with a portable 18-channel system. Mean target amplitudes were extracted over fronto-central (N100: Fz, F3, F4, Cz; 75–150 ms) and centro-parietal (P300: CP3, CP4, Cz, Pz; 300–600 ms) regions of interest. Higher DSO severity was significantly associated with attenuated (less negative) target N100 amplitudes (*r* = .380, *p* = .039), an effect confirmed in a linear mixed-effects model across electrodes (*β* = 0.293 *µ*V per SD, *p* = .039). These preliminary findings suggest that DSO may contribute distinct variance to early automatic attentional processing and warrant larger confirmatory studies using higher-density recordings, affective paradigms, and clinical diagnostic controls. We encourage future research on female participants from non-WEIRD contexts to broaden our understanding of trauma related disorders.

## 1. Introduction

Complex post-traumatic stress disorder (cPTSD) is a chronic and debilitating condition that results from prolonged and repeated exposure to interpersonal trauma (emotional, physical, and sexual abuse), often in contexts of entrapment or dependency, such as sustained childhood maltreatment (Cloitre et al., 2014; Ford and Courtois, 2021; Sloan and Beck, 2022). Unlike post-traumatic stress disorder (PTSD), which is typically associated with single-incident trauma, cPTSD is a more common condition that reflects the cumulative effects of chronic victimisation and is associated with greater functional impairment and distress (Karatzias et al., 2019).

The core symptoms of PTSD are re-experiencing, avoidance of traumatic reminders, and a sense of current threat (World Health Organization, 2018). In addition to these, the novel diagnosis of cPTSD (Maercker, 2021) also includes disturbances in self-organization (DSO), which include affective dysregulation, negative self-perception, and disturbances in relationships (World Health Organization, 2018). A defining feature of cPTSD is long-lasting emotional dysregulation, manifested in difficulties modulating distress, emotional numbness, and persistent self-judgments characterised by shame, guilt, and worthlessness (Ford and Courtois, 2021). Disturbances in self-organisation further increase vulnerability to paranoia, auditory phenomena, and intrusive imagery, suggesting that negative self-beliefs and affective instability increase threat perception and emotional reactivity (Panayi et al., 2024). In addition, individuals with cPTSD frequently show cognitive impairments, including reduced selective attention and visual memory, consistent with trauma-related changes in cognitive resources towards threat detection (Schöndorf et al., 2025).

Despite its clinical significance, cPTSD remains diagnostically challenging, given its overlap of symptoms with disorders characterised by emotional dysregulation, altered self-concept, and relational instability, such as borderline personality disorder, dissociative disorders, depression, and substance-use disorders (Cloitre et al., 2014; Ford and Courtois, 2021). High rates of co-morbidity, particularly with borderline personality disorder, depression, anxiety, and dissociation, have been consistently documented, especially among individuals exposed to cumulative interpersonal trauma (Lonnen and Paskell, 2024). Identifying objective neurobiological markers can help delineate the neural mechanisms underlying cPTSD and facilitate its differentiation from related disorders.

Neural measures such as event-related potentials (ERPs) are promising for studying these mechanisms. To date, specific ERP correlates of cPTSD remain largely underexplored (Bryant et al., 2022; Iffland et al., 2023). In contrast, a wide range of studies have observed ERP abnormalities in PTSD. A recent meta-analysis (Miller et al., 2021) shows that ERP abnormalities in PTSD are highly dependent on the emotional context of task stimuli: PTSD is associated with increased processing of affective stimuli, and reduced processing of non-affective stimuli.

In conventional oddball paradigms with neutral stimuli, PTSD was associated with an increase in target N100 amplitude (McFarlane et al., 1993; Felmingham et al., 2012; Zukerman et al., 2018), suggesting increased automatic attention to subtle non-affective stimuli in early sensory processing. In contrast, in these same paradigms, PTSD is associated with reduced P300 target amplitude (Veltmeyer et al., 2005; Johnson et al., 2013), indicating decreased resource allocation and sustained conscious attention to auditory and visual information relevant to the task. In addition, this reduced processing is strongly associated with symptoms of numbness and avoidance (Felmingham et al., 2002; Araki et al., 2005). To our knowledge, it is unknown whether and how symptoms of the DSO cluster of cPTSD contribute to the ERP differences observed in oddball tasks.

Notably, most studies on ERP correlates of PTSD do not consider female participants. This is the case even though women are more vulnerable than men to developing PTSD in various trauma contexts, mainly due to differential exposure to chronic interpersonal violence and childhood abuse (Ben-Ezra et al., 2018; Cloitre et al., 2019). For cPTSD, studies found mainly no gender prevalence differences, with higher rates in women likely reflecting greater exposure to interpersonal trauma rather than biological susceptibility (Lonnen and Paskell, 2024). Furthermore, most neuroscience studies have historically used Western, Educated, Industrialised, Rich, and Democratic (WEIRD) samples, with ERP studies on PTSD not being an exception (Johnson et al., 2013; Miller et al., 2021). All of this creates the need to explore the ERP correlates of trauma related disorders in diverse populations and contexts, extending beyond WEIRD male samples.

In the present exploratory study, we examine ERP correlates of early sensory processing and attention in Peruvian women with cPTSD symptoms using an auditory oddball paradigm. Adopting a dimensional approach, our design allows for an initial exploration of potential neurocognitive functioning differences specific to both clusters of symptoms (PTSD and DSO) that characterise the condition. Focusing on women from the Global South, this study aims to expand the neurocognitive understanding of cPTSD beyond traditional PTSD frameworks, advance cross-cultural perspectives on trauma-related psychopathology, and support more inclusive neuroscience of mental health (Mushtaq and Ibáñez, 2025).

## 2. Methods

### 2.1. Participants

Participants were adult women living in Lima who reported having experienced violence or other traumatic events in their lives. Public recruitment through printed advertisements was conducted in three types of institutions: public mental health centres, women’s support organisations, and universities. This strategy allowed the inclusion of participants from both clinical and community backgrounds, ensuring variability in trauma exposure and severity of symptoms. Exclusion criteria during recruitment were self-reports of neurological disorders, current substance dependence, psychotic disorders, psychiatric medication intake, and uncorrected hearing impairments. All participants provided their informed written consent according to the ethical standards of the local ethics committee (approval code: 107-2023-CEICVyT/PUCP).

The questionnaire, behavioural and EEG data from complete recording sessions were available for 42 participants. Eight were excluded according to the EEG processing criteria described in Section 2.6. Of the remaining participants, one was excluded for conflicting duplicate questionnaire entries and three for a target hit rate below 75%, adapting the behavioural criterion of ERP CORE (Kappenman et al., 2021).

The final sample included 30 female participants aged 18–55 years (*M* = 25.7, *SD* = 8.47). Most of the participants were university students (*n* = 22, 73%); the remainder had completed higher education (*n* = 6, 20%) or had not completed higher education (*n* = 2, 7%). Participants completed the Spanish version of the International Trauma Questionnaire (ITQ) (O’Higgins et al., 2022) to assess PTSD and cPTSD symptoms. Table 1 summarises the clinical characteristics of the final sample according to the ITQ scores, and Figure 1 shows their distribution. Furthermore, qualitative self-reports from participants of their traumatic experiences were classified according to the Trauma Typology Model (Terr, 1991): 19 participants (63%) reported Type 1 trauma (single-event) and 11 (37%) reported Type 2 trauma (repeated or prolonged). This classification, like the ITQ scores, was based solely on self-report; no clinician-administered diagnostic assessment was conducted.

**Table 1:** ITQ symptom scores of participants (n = 30).

| Variable | M | SD | Min | Max | Skewness | Kurtosis |
|---|---|---|---|---|---|---|
| **ITQ Scores** |  |  |  |  |  |  |
| PTSD | 13 | 5.41 | 2 | 23 | -.142 | -.891 |
| DSO | 11.70 | 5.15 | 2 | 19 | -.256 | -1.064 |

*Note.* *M* = mean; *SD* = standard deviation. Kurtosis is reported as excess of Kurtosis (Fisher), where normal distribution has a value of 0.

**Figure 1:**
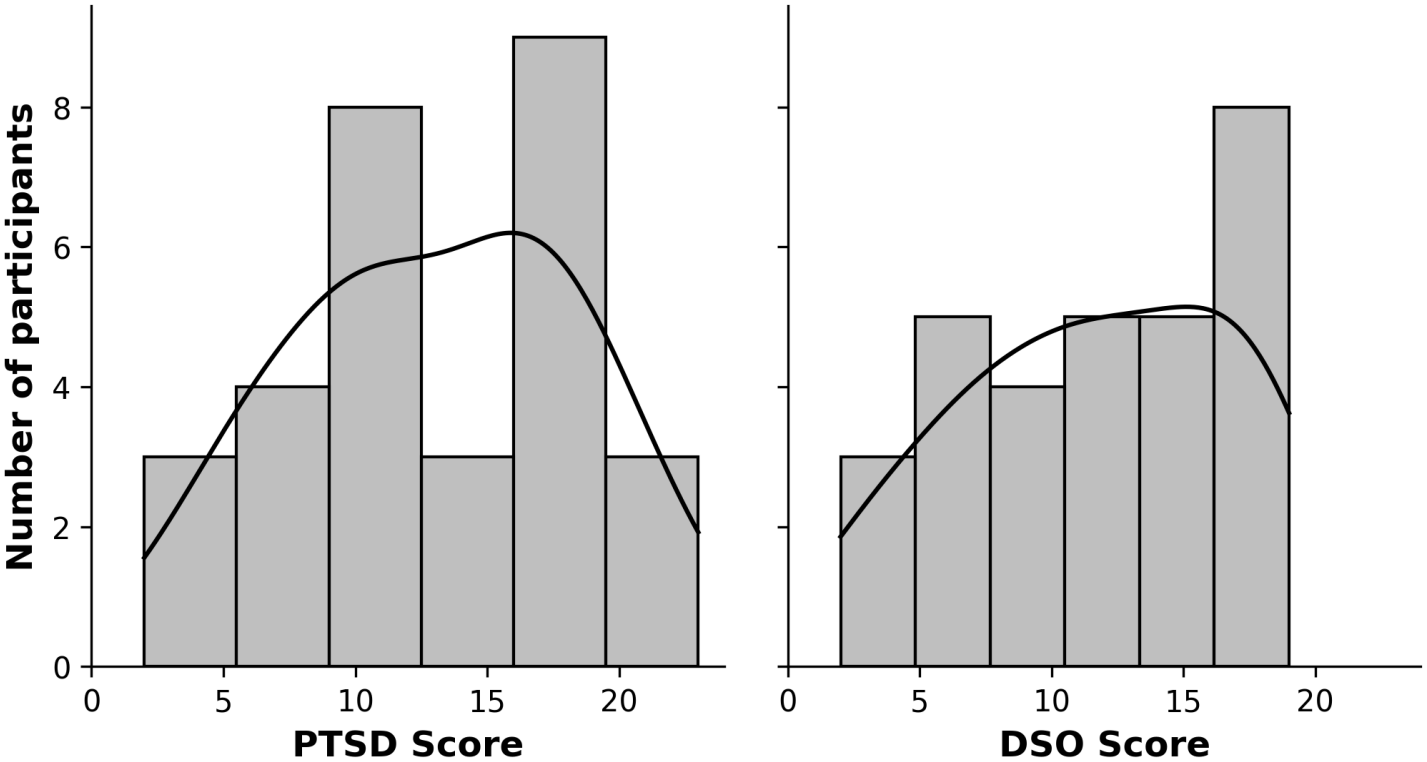
Distribution of ITQ symptoms scores. This graph shows that there is a slight skewness towards positive values in both scores.

### 2.2. Self-report measurements

Symptoms of cPTSD were assessed using the Spanish adaptation of the ITQ (O’Higgins et al., 2022). The instrument comprises 18 self-report items organised into two broad domains: PTSD and DSO symptoms. Participants rated the extent to which each symptom had distressed them during the previous month on a 5-point Likert scale ranging from 0 (“not at all”) to 4 (“extremely”). Previous research has demonstrated excellent internal consistency for the total scale (*α* = .975), the PTSD symptom cluster (*α* = .91), and the DSO symptom cluster (*α* = .93) (O’Higgins et al., 2022). Goodness-of-fit indices based on the 12 core items corresponding to PTSD symptoms indicated acceptable model fit (CFI = .868, TLI = .835, SRMR = .063, RMSEA = .144) (O’Higgins et al., 2022).

### 2.3. Auditory Oddball task

The participants completed an auditory oddball paradigm designed to elicit the P300 component (Williams et al., 2020). The task was implemented in PsychoPy (v2023.2) and was conducted on a standard Windows workstation in an acoustically isolated room without electrical shielding. To minimise environmental noise, all external electronic devices were disconnected during data acquisition. The paradigm followed the framework of (Williams et al., 2020), adapted from the classic oddball task of Sutton (Sutton et al., 1965).

Each participant was presented with 650 auditory stimuli, with inter-stimulus intervals (ISIs) varying between 900 and 1100 ms. Standard tones (1000 Hz, 175 ms duration) comprised 85% of the stimuli, while target tones (1500 Hz, 175 ms) comprised 15%. The stimuli were distributed over ten blocks, each containing ten target tones. Each block began with three consecutive standard tones, followed by a pseudorandom sequence in which the target tones were preceded by a minimum of five and a maximum of 35 standard tones.

Before the main task, participants completed two short practice trials to confirm reliable discrimination between tones. During the main session, participants were instructed to keep their eyes closed and press the space bar whenever they detected a target tone, minimising visual distractions and maximising auditory focus (Sutton et al., 1965). Stimuli were delivered through Beyerdynamic DT 770 PRO headphones to ensure consistent sound quality and precise temporal delivery.

Behavioural performance was recorded throughout the task, including accuracy (hit and false alarm rates) and reaction times for target detection, which served as behavioural indices of attention processing. Following Kappenman et al. (2021), participants were discarded if they had a hit rate (defined as the correct detection of a high tone) below 75% in the high-tone detection task.

### 2.4. EEG recording

EEG data were recorded using an Emotiv Epoc Flex headset equipped with 18 electrodes positioned at Fp1, Fp2, FT7, FT8, P7, P8, O1, O2, F3, F4, CP3, CP4, Pz, Fz, Oz, Cz, CMS (left earlobe), and DRL (right earlobe). This device has a built in bandpass filter of 0.2-45Hz and digital notch filters at 50 and 60Hz (EMOTIV, 2023). The sampling rate was 128 Hz (Duvinage et al., 2013) and electrode impedances were maintained below 20 kΩ throughout the recording to ensure optimal signal quality. The electrode configuration followed (Williams et al., 2020) and provided adequate spatial coverage of the frontocentral and parietal regions relevant to ERP components, while maintaining the portability and feasibility required for the collection of community-based clinical data. The number of electrodes was also intentionally limited to minimise participant discomfort and stress, given the increased sensitivity of individuals with cPTSD. Stimulus presentation and EEG acquisition were synchronized using the Lab Streaming Layer (LSL) framework (Kothe et al., 2025) to ensure temporal precision. A pre-stimulus baseline period was included in all analyses to enable accurate comparison of ERP amplitudes.

### 2.5. Procedure

Before the EEG session, participants completed an online sociodemographic questionnaire that assessed age, psychiatric history, and current or past mental health treatment. They also completed the Spanish versions of the ITQ (O’Higgins et al., 2022) to assess cPTSD symptoms. After completing these online assessments, participants scheduled their in-person EEG session and received instructions to arrive with clean, dry hair free of styling products to ensure optimal electrode conductivity. Upon arrival, the EEG cap and electrodes were fitted and the placement of the headset was verified. Before starting the auditory oddball task, a brief signal-quality check (approximately 15 seconds) was performed with alternating eyes-open and eyes-closed segments to confirm electrode stability. Following the task, the participants received post-session hair care instructions and were fully informed about the study procedures.

### 2.6. EEG preprocessing

All preprocessing of the EEG data was conducted using the `MNE` library v1.12.1 (Gramfort et al., 2013) in Python, with data organised in BIDS format using `MNE-BIDS` v0.19.0 (Appelhoff et al., 2019). Fp1 and Fp2 were set as electrooculographic (EOG) channels, leaving 14 EEG channels. Bad EEG channels were automatically identified with the `NoisyChannels` class of `PyPREP` v0.6.0 (Appelhoff et al., 2026), applied to a detrended copy of the data (removal of trends below 1 Hz). Channels were flagged as bad if they contained a missing or flat signal, or by the deviation and high-frequency noise criteria; the correlation and RANSAC criteria were not applied because of the sparse montage. Subsequently, a bandpass filter (0.2–30 Hz) was applied before interpolating the electrodes marked as bad. Then, a common average reference was applied before running an Independent Component Analysis (ICA) on a copy of the signal that was high-pass filtered at 1 Hz to remove slow drifts, with bad channels interpolated and average-referenced in the same way (Rodrigues et al., 2021). ICA used the extended Infomax algorithm, with the number of components set to the MNE default. Components were removed if the ICLabel tool (v0.8.1) (Li et al., 2022; Pion-Tonachini et al., 2019) classified them in a category other than brain or other with a probability greater than 0.9, or if they correlated with the EOG channels (Fp1, Fp2) above a *z*-score threshold of 3. The ICA solution was then applied to the 0.2–30 Hz data.

Our experiment implementation in Psychopy sent an event marker to the EEG recording only for target tones, approximately 0.9 to 1.1 seconds after tone onset. The onsets of all 650 tones were therefore reconstructed from the PsychoPy log. For each participant, the time of each target marker in the EEG was compared with the time of the same marker in the PsychoPy log. A least-squares line was fitted to this offset as a function of PsychoPy time, to account for drift between the two clocks, and was used to convert the PsychoPy onset times of all tones to EEG time. In a leave-one-out test, the fitted line predicted the omitted markers with a median error of 4.9 ms, below one EEG sample (7.8 ms). Audio output latency was not measured.

Epochs were extracted from −0.2 to 0.8 s taking each auditory stimulus as the reference event (Kappenman et al., 2021). The Autoreject (v0.4.3) tool was used to detect bad epochs and discard them if they could not be repaired by interpolation (Jas et al., 2017, 2016); the candidate number of channels interpolated per epoch ranged from 1 to 4, and all other parameters were left at their default values. After this, a baseline correction based on the −200 to 0 ms pre-stimulus interval was applied.

Subsequently, the epochs within each participant were averaged separately for target and standard tones; analyses were based on the target potentials. Each ERP component was defined following the time intervals and ROIs found in the seminal literature and previous findings in PTSD research (Polich, 2007; Javanbakht et al., 2011; Johnson et al., 2013; Miller et al., 2021). For N100, the interval was 75 to 150 ms, and its ROI comprised the Fz, F3, F4 and Cz electrodes, in order to cover the fronto-central regions. For P300, the interval was 300 to 600 ms (Kappenman et al., 2021) and its ROI consisted of electrodes CP3, CP4, Cz, and Pz, with the objective of covering centro-parietal regions.

Participants were excluded if they met at least one of the following criteria: (1) more than 20% of the EEG channels (i.e., three or more of 14) were marked as bad, or any midline channel (Fz, Cz or Pz) was marked as bad (*n* = 2); (2) fewer than 50% of target epochs (fewer than 50 of 100) or of standard epochs (fewer than 275 of 550) were retained after artefact rejection (*n* = 5); or (3) an absolute *z*-score greater than 3 (|*z*| > 3) in the mean ROI amplitude of any of the following ERP measures: N100 and P300 to target and standard tones, and the P300 target-minus-standard difference, computed across the 31 participants who met all other inclusion criteria (*n* = 1).

### 2.7. Statistical analyses

All analyses were exploratory and followed two steps, applied in the same way to both ERP components (N100 and P300) and both symptom scores (PTSD and DSO); *p* values were not corrected for multiple comparisons, and all tests were two-sided with *α* = .05. First, to assess the general relationship between symptomatology and ERPs, the `pingouin` package v0.7.0 (Vallat, 2018) in Python was used to perform Pearson correlations between the mean amplitudes of N100 and P300 to target tones, each averaged across all electrodes within their respective ROI, and ITQ symptom severity scores (PTSD and DSO). Shapiro–Wilk tests indicated no departure from normality for any variable, and Henze–Zirkler tests indicated no departure from bivariate normality for any pair (all *p > .*05).

Second, significant correlations were followed up with linear mixed models fitted in R v4.3.3 (R Core Team, 2024) with the `lme4` package v1.1.38 (Bates et al., 2015), to examine whether the association held when the amplitudes at each ROI electrode were modelled and between-participant variability was taken into account, using the model *amplitude* ∼ *score* × *electrode* + (1 | *participant*). Amplitude was the mean amplitude of the N100 or P300 to target tones at each electrode of the ROI, and score was the ITQ score standardised across participants (*z*-scores, one value per participant), so that its effect is expressed in *µ*V per standard deviation. Electrode was a fixed factor with sum-to-zero contrasts, so that the score effect corresponds to the slope averaged across electrodes, and the random intercept accounted for the repeated electrodes within each participant. Fixed effects were tested with Type III *F* tests using Satterthwaite’s approximation for degrees of freedom, as implemented in the `lmerTest` package v3.2.0 (Kuznetsova et al., 2017).

To visualise how EEG activation patterns can vary by symptomatology, participants were divided into three groups based on the quartiles of each ITQ score: the lower quartile, the interquartile range, and the upper quartile. To obtain the grand-averaged ERP waveforms for each group, the averaged target epochs of individual participants were grand-averaged. Subsequently, the target ROIs were assessed by computing the mean amplitude across all electrodes that comprise them. Corresponding topographic maps for each group were added to illustrate the activation distributed across the scalp, averaged over the time window of each component.

## 3. Results

Results revealed a significant positive correlation between the DSO score and N100 amplitude (Table 2, Figure 2). Because the N100 is a negative deflection, this positive correlation indicates smaller (less negative) N100 amplitudes in participants with higher DSO scores. The correlation between the PTSD score and N100 amplitude was in the same direction but did not reach significance, and P300 amplitude was not associated with either score. Following the two-step approach, the N100–DSO association was further examined with a linear mixed model.

**Table 2:** Relationship Between ERP Amplitude Across ROI Electrodes and Clinical Scales.

|  | PTSD Score |  |  | DSO Score |  |  |  |
| Potential | *r* | 95% CI | *p* | *r* | 95% CI | *p* | *n* |
|---|---|---|---|---|---|---|---|
| N100 | .326 | [-.04, .61] | .079 | .380 | [.02, .65] | .039 | 30 |
| P300 | -.095 | [-.44, .27] | .619 | .016 | [-.35, .37] | .932 | 30 |

*Note.* *r* = Pearson correlation coefficient between the ITQ score and the mean amplitude to target tones averaged across the ROI electrodes (N100: Fz, F3, F4, Cz; P300: CP3, CP4, Cz, Pz). CI = confidence interval. All tests two-tailed and uncorrected for multiple comparisons (exploratory analyses). Because the N100 is a negative deflection, positive *r* values indicate smaller (less negative) N100 amplitudes with higher scores. *n* = number of participants.

**Figure 2:**
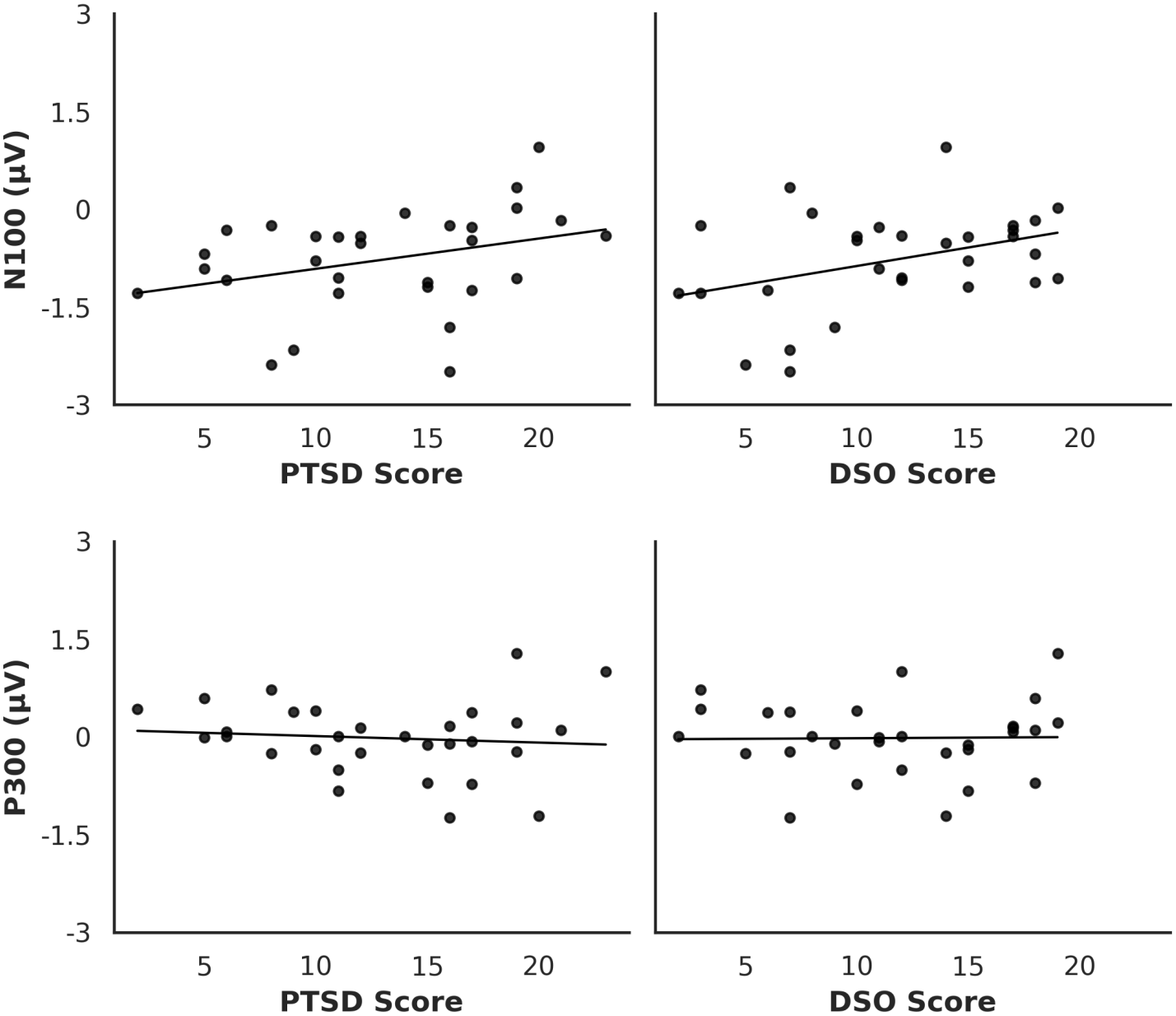
Relationship between ITQ scores and ERP mean amplitudes to target tones averaged across ROI electrodes. Top row: N100 (Cz, F3, F4, and Fz); bottom row: P300 (CP3, CP4, Cz, and Pz). The x-axis represents the PTSD (left) or DSO (right) score, and the y-axis represents the mean amplitude in *µ*V, computed by averaging the data points within the fixed time window of each component. Each dot represents one participant (*n* = 30). Black lines depict the linear trend. Higher DSO scores were associated with smaller (less negative) N100 amplitudes (Pearson’s *r*; see Table 2), and the association with the PTSD score was in the same direction but not significant; P300 amplitude was not associated with either score.

To examine whether the N100–DSO association held when the amplitudes at each ROI electrode were modelled and between-participant variability was taken into account, a linear mixed-effects model with a random intercept for participant was fitted to N100 amplitudes to target tones (Table 3). The association was maintained: higher DSO scores were associated with smaller (less negative) N100 amplitudes across electrodes. N100 amplitude also differed across electrodes, whereas the DSO × Electrode interaction did not reach significance, indicating no evidence that the association differed across electrodes. This pattern is illustrated in Figure 3, which shows grand-averaged waveforms and topographies for participants in the lower quartile, interquartile range and upper quartile of the DSO score. The corresponding figures for the remaining combinations of ERP component and ITQ score are provided for visualisation in Appendix A (Figures A.4, A.5 and A.6).

**Table 3:** Linear Mixed Model of N100 Amplitude to Target Tones by DSO Score and Electrode.

| Effect | *β* | *SE* | 95% CI | *F*(*df*) | *p* |
|---|---|---|---|---|---|
| DSO | 0.293 | 0.135 | [0.028, 0.557] | 4.71 (1, 28) | .039 |
| Electrode | – | – | – | 3.74 (3, 84) | .014 |
| DSO × Electrode | – | – | – | 2.34 (3, 84) | .079 |

*Note.* Type III *F* tests with Satterthwaite degrees of freedom (*n* = 30). DSO scores were standardised; *β* is the change in amplitude (*µ*V) per 1 SD of the DSO score, averaged across electrodes (sum contrasts). CI = Wald 95% confidence interval.

**Figure 3:**
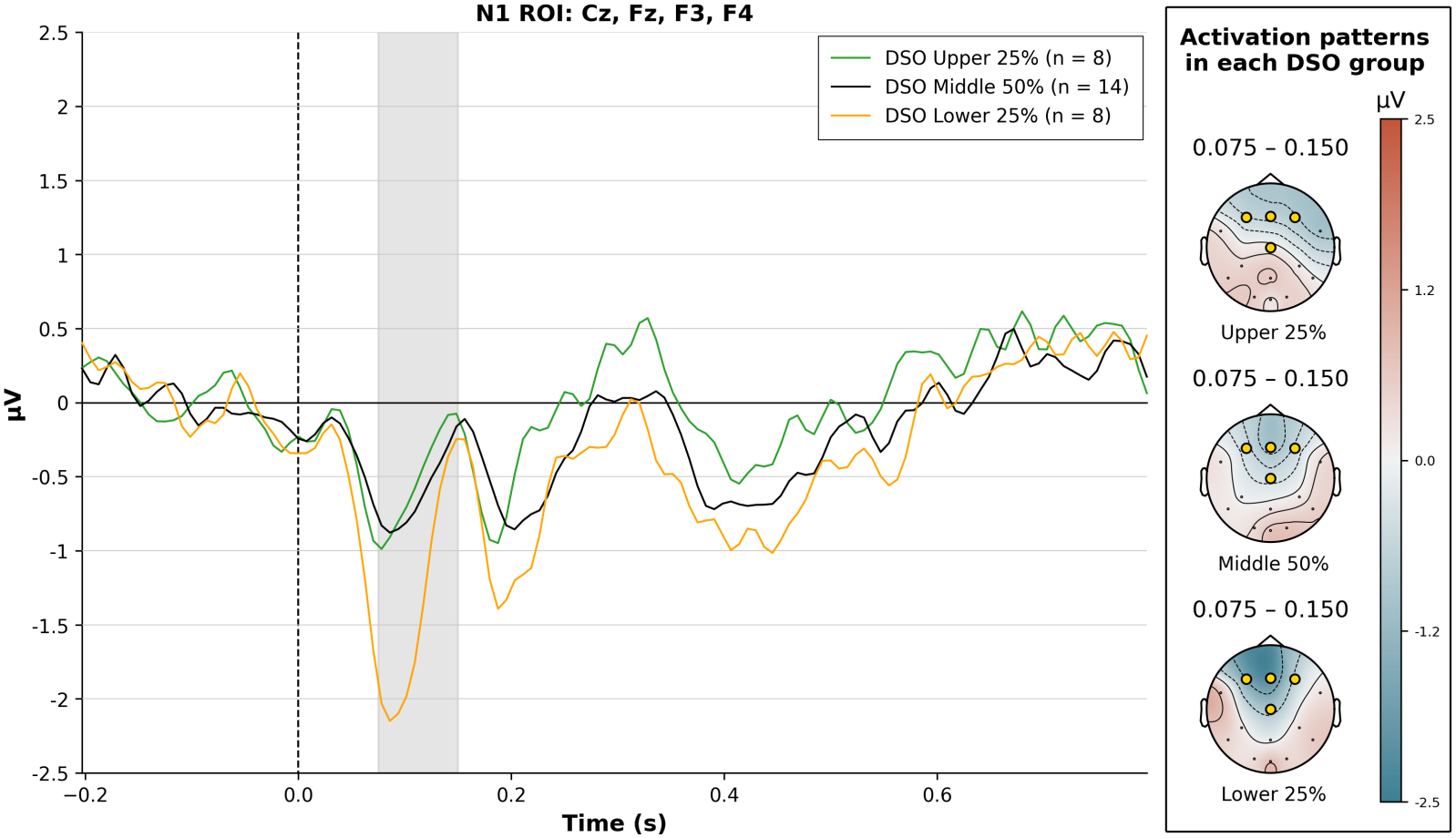
N100 waveforms by DSO score group. Waveforms were computed by averaging target epochs within participants and then within groups, and correspond to the mean of the ROI electrodes (Cz, Fz, F3, and F4) across the epoch time window (–0.2 to 0.8 s relative to target stimulus onset). Participants were grouped based on their DSO score: above Q3 (Upper 25%, *n* = 8, green waveform), between Q1 and Q3 (Middle 50%, *n* = 14, black waveform), or below Q1 (Lower 25%, *n* = 8, orange waveform). The gray shading indicates the N100 analysis window (0.075 to 0.150 s). Topographic maps show the average scalp distribution for each group within the N100 window, using a fixed color scale from −2.5 *µ*V (blue) to +2.5 *µ*V (red), with 0 as white. ROI electrodes are highlighted in yellow. Descriptively, the lower quartile group showed a larger (more negative) N100 than the middle and upper groups, in line with the positive correlation between DSO score and N100 amplitude (Table 2). Groups are shown for visualisation only; all statistical analyses used continuous scores.

## 4. Discussion

This first study of electrophysiological correlates of cPTSD symptoms in Peruvian women provides preliminary neurocognitive data from an understudied non-WEIRD context. Using an auditory oddball paradigm and adopting a dimensional approach, we found that higher DSO severity was associated with attenuated (less negative) early auditory target N100 amplitudes across the fronto-central ROI. In addition, we found no significant global correlations between continuous symptom scores and mean P300 amplitudes. These preliminary findings suggest that DSO may contribute to the variance in early sensory-attention processing not fully accounted for by core PTSD severity in this population (see Appendix B.2 for a complementary analysis).

### 4.1. Potential neural correlates of Disturbances in Self-Organization

Our findings diverge from the previously observed pattern of enhanced target N100 in oddball tasks with non-affective stimuli in individuals with PTSD (McFarlane et al., 1993; Felmingham et al., 2012; Zukerman et al., 2018). This has been posited to reflect increased automatic attention in early sensory processing. In turn, our observed attenuation of N100 amplitudes may be associated with the affective dysregulation and emotional numbness that characterise DSO (Ford and Courtois, 2021).

Extending the over-modulation model of trauma (Zukerman et al., 2023; Lanius et al., 2010), chronic self-regulation disturbances may reduce early cortical sensory gain through dissociative suppression of neutral sensory input, potentially involving increased prefrontal cortex activation and reduced amygdala activity. However, our two-tone oddball paradigm does not elicit the affective or novelty salience that can drive the early differences in attentional processing observed in individuals with PTSD (Zukerman et al., 2018). Alternatively, the observed reduced N100 may index lower tonic alertness or attentional disengagement during our eyes-closed task.

Contrary to meta-analytic findings of reduced target P300 in individuals with PTSD (Johnson et al., 2013; Miller et al., 2021), neither PTSD nor DSO scores correlated with P300 amplitude in our sample. Our study is not directly comparable to this body of evidence gathered from male combat veterans in WEIRD settings, often with severe chronic clinical PTSD and mixed medication status. In turn, our sample consisted predominantly of unmedicated Peruvian women recruited from university and community settings who reported a wide range of cPTSD symptoms. Our null findings on P300 amplitude differences may reflect either preserved conscious attentional resource allocation or a different cognitive manifestation in this cohort. Nevertheless, the limitations of our EEG setup (see Section 4.2) do not allow us to rule out a true small-to-moderate P300 effect.

### 4.2. Limitations and future research

This study represents an initial effort to characterise ERP markers of complex trauma in a Peruvian sample of women. Although our sample size is comparable to previous studies with clinical samples (Miller et al., 2021), it provides limited statistical power to detect small-to-moderate dimensional associations. Notably, our approach did not control for depression, anxiety, dissociation, or borderline traits, all of which overlap heavily with symptoms of cPTSD (Cloitre et al., 2014; Ford and Courtois, 2021). Furthermore, our sample was not WEIRD in geographic and cultural terms, but it was relatively well educated: 73% of the participants were university students.

EEG was recorded in an acoustically isolated room without electromagnetic shielding, which may have increased susceptibility to ambient electrical noise. In addition, auditory stimuli were delivered through a headset in contact with the skull, potentially generating electric interference during recording. Although our portable EEG system (Emotiv Epoc Flex) has shown acceptable reliability for ERP research (Williams et al., 2020), the equipment can introduce signal-to-noise constraints in our specific paradigm compared to clinical-grade equipment.

The Emotiv system does not provide independent bilateral mastoid/earlobe channels for offline re-referencing as commonly observed in the literature (Kappenman et al., 2021), therefore we opted for common average referencing as indicated in Section 2.6 (Williams et al., 2020). This could have reduced the amplitudes of P300 in the central-parietal region and attenuated the effects of symptoms of cPTSD (see Appendix B.1 for details on ERP elicitation). Furthermore, our experimental implementation included trigger markers for the target tones at the end of each trial. We opted for reconstructing the onset of the auditory stimuli for all conditions using a linear method (see Section 2.6), and we did not control for the audio output latency. This could have potentially impacted the latency of our reported ERPs and the time-windows defined for our calculations (Williams et al., 2021).

We hope that this first exploratory study of ERP correlates of cPTSD in women from the Global South will motivate further research on early automatic sensory processing as biomarkers of cPTSD. Future work should consider examining neutral and affective oddball conditions (Miller et al., 2021), include clinical diagnostic interviews and comorbidity controls (Ford and Courtois, 2021), and test whether early N100 attenuation specifically tracks affective numbness or hyperarousal within DSO (Zukerman et al., 2023). In addition, interpretations of gender effects in cPTSD should consider an in-depth analysis of the type, severity, and sociocultural context of trauma. In general, we believe that our initial understanding of ERP correlates of cPTSD among Peruvian women provides a critical opportunity to examine the neurocognitive sequelae of chronic trauma in under-represented populations, extending previous gender-focused psychometric research in Peru (Gyr et al., 2026).

## 6. CRediT authorship contribution statement

**Sareli Gibaja:** Conceptualisation, Methodology, Software, Investigation, Writing - Original Draft. **Daniel Falcón:** Software, Formal Analysis, Visualisation, Writing - Original Draft. **Emilia Gyr:** Methodology, Investigation, Writing - Review and Editing. **Alanise Dolly:** Investigation, Writing - Review and Editing. **Francisco Morote:** Methodology, Writing - Review and Editing. **Renato Paredes:** Conceptualisation, Methodology, Formal Analysis, Supervision, Writing - Original Draft.

## 8. Availability of data and materials

The code used to produce the analysis and visualizations presented in this manuscript can be found at: https://github.com/neuropucp/cptsd-p300

## Data Availability

All data produced in the present study are available upon reasonable request to the authors

## 9. Acknowledgements

We acknowledge the Peruvian Ministry of Women and Vulnerable Populations for helping with participant recruitment through the National Programme “Aurora” and their Women’s Emergency Centres.

## Appendix A. Supplementary figures

Grand-averaged waveforms and topographies for participants in the lower quartile, interquartile range and upper quartile of the ITQ scores, for the combinations of ERP component and ITQ score not shown in the main text. These figures are provided for visualisation only.

**Figure A.4:**
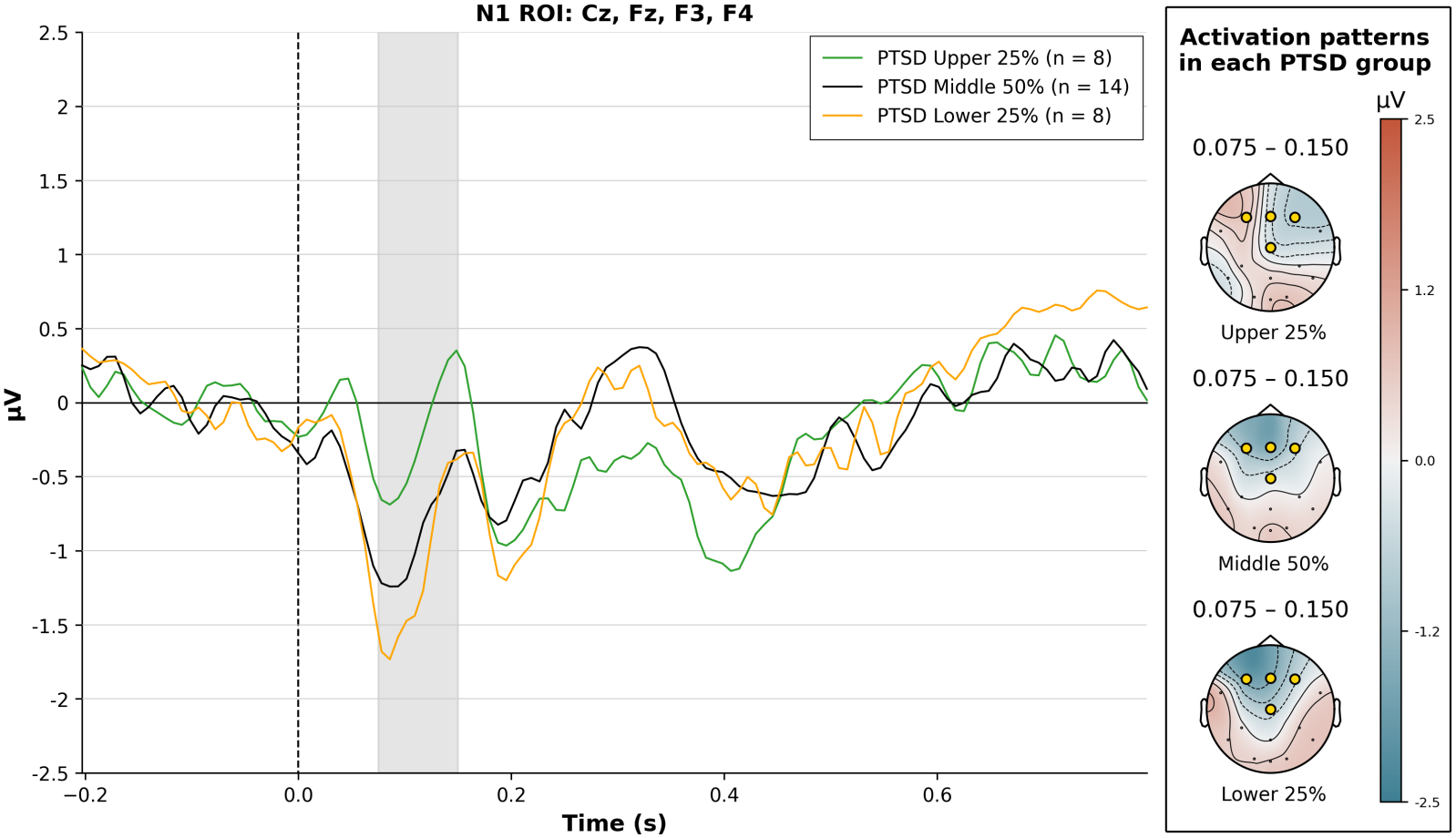
N100 waveforms by PTSD score group. Waveforms were computed by averaging target epochs within participants and then within groups, and correspond to the mean of the ROI electrodes (Cz, Fz, F3, and F4) across the epoch time window (–0.2 to 0.8 s relative to target stimulus onset). Participants were grouped based on their PTSD score: above Q3 (Upper 25%, *n* = 8, green waveform), between Q1 and Q3 (Middle 50%, *n* = 14, black waveform), or below Q1 (Lower 25%, *n* = 8, orange waveform). The gray shading indicates the N100 analysis window (0.075 to 0.150 s). Topographic maps show the average scalp distribution for each group within the N100 window, using a fixed color scale from −2.5 *µ*V (blue) to +2.5 *µ*V (red), with 0 as white. ROI electrodes are highlighted in yellow. Descriptively, N100 amplitude decreased from the lower to the upper quartile group, although the correlation between PTSD score and N100 amplitude was not significant (Table 2). Groups are shown for visualisation only; all statistical analyses used continuous scores.

**Figure A.5:**
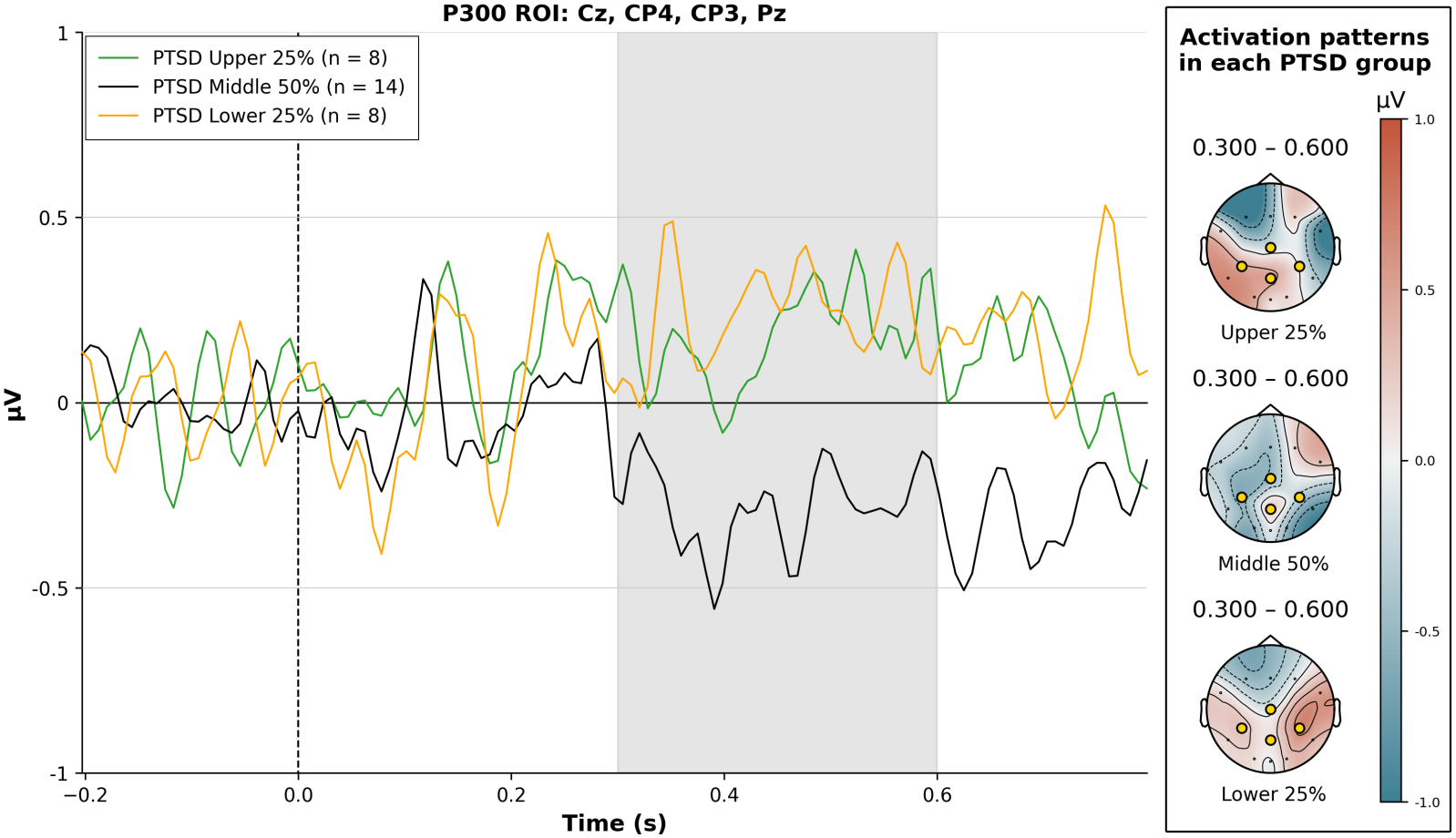
P300 waveforms by PTSD score group. Waveforms were computed by averaging target epochs within participants and then within groups, and correspond to the mean of the ROI electrodes (CP3, CP4, Cz, and Pz) across the epoch time window (–0.2 to 0.8 s relative to target stimulus onset). Participants were grouped based on their PTSD score: above Q3 (Upper 25%, *n* = 8, green waveform), between Q1 and Q3 (Middle 50%, *n* = 14, black waveform), or below Q1 (Lower 25%, *n* = 8, orange waveform). The gray shading indicates the P300 analysis window (0.30 to 0.60 s). Topographic maps show the average scalp distribution for each group within the P300 window, using a fixed color scale from −1 *µ*V (blue) to +1 *µ*V (red), with 0 as white. ROI electrodes are highlighted in yellow. Descriptively, P300 amplitude did not vary consistently with PTSD score group, in line with the absence of a correlation (Table 2). Groups are shown for visualisation only; all statistical analyses used continuous scores.

**Figure A.6:**
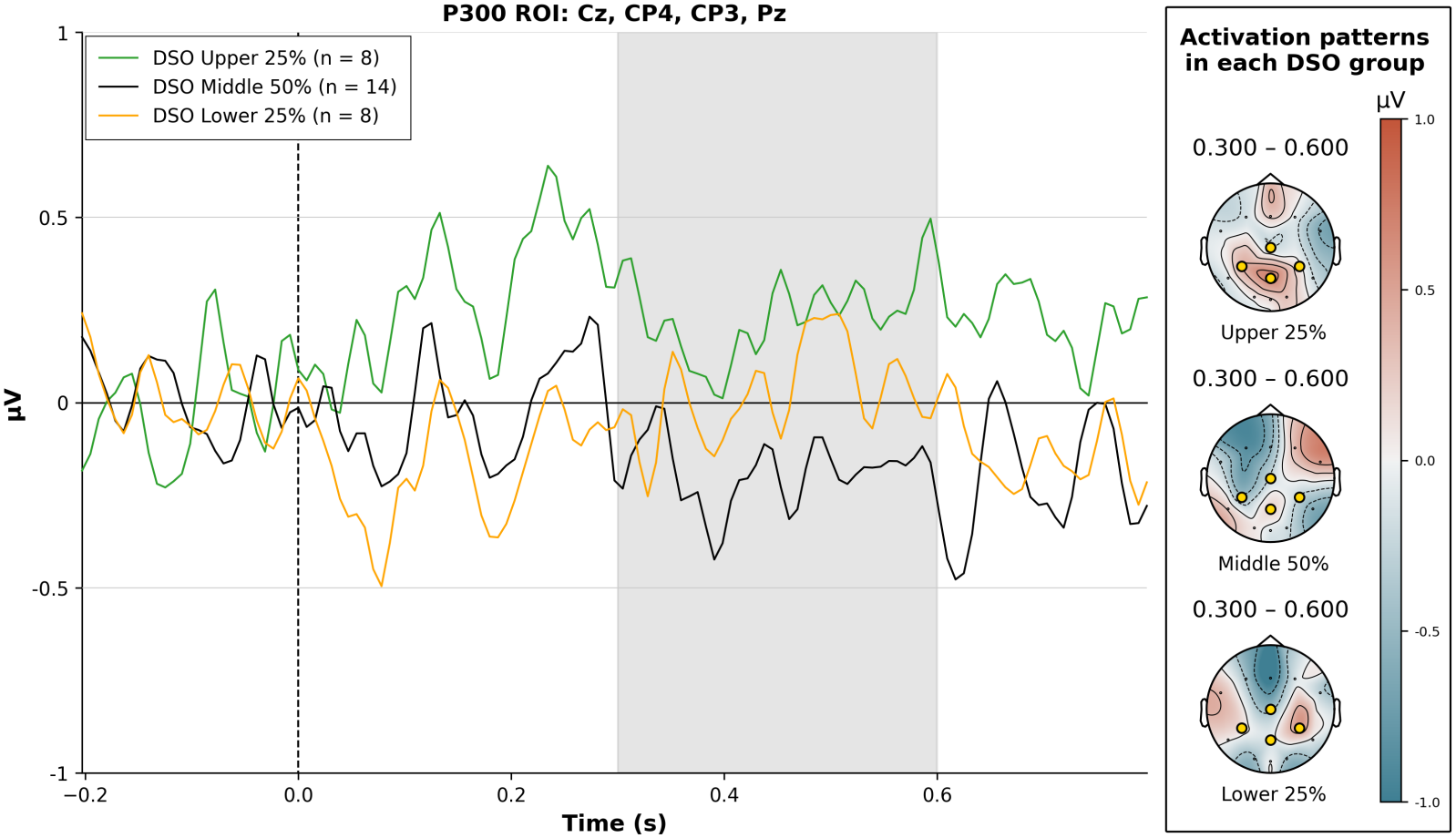
P300 waveforms by DSO score group. Waveforms were computed by averaging target epochs within participants and then within groups, and correspond to the mean of the ROI electrodes (CP3, CP4, Cz, and Pz) across the epoch time window (–0.2 to 0.8 s relative to target stimulus onset). Participants were grouped based on their DSO score: above Q3 (Upper 25%, *n* = 8, green waveform), between Q1 and Q3 (Middle 50%, *n* = 14, black waveform), or below Q1 (Lower 25%, *n* = 8, orange waveform). The gray shading indicates the P300 analysis window (0.30 to 0.60 s). Topographic maps show the average scalp distribution for each group within the P300 window, using a fixed color scale from −1 *µ*V (blue) to +1 *µ*V (red), with 0 as white. ROI electrodes are highlighted in yellow. Descriptively, P300 amplitude did not vary consistently with DSO score group, in line with the absence of a correlation (Table 2). Groups are shown for visualisation only; all statistical analyses used continuous scores. Note the different amplitude and color scales from the N100 figures.

## Appendix B. Supplementary analyses

### Appendix B.1. Grand-averaged waveforms and manipulation check

To verify that the oddball task elicited the expected responses, the target and standard tones were compared in the whole sample with Wilcoxon signed-rank tests on mean amplitudes, for the N100 at Cz and P300 at Pz. These electrode positions were chosen based on reports observed in clinical (Javanbakht et al., 2011; Miller et al., 2021) and non-clinical research (Kappenman et al., 2021). Grand-averaged waveforms are shown in Figure B.7, and descriptive statistics in Table B.4. N100 amplitudes at Cz were more negative for target than for standard tones, with a medium effect size, whereas P300 amplitudes at Pz were numerically larger for target than for standard tones, but this difference was not significant and the effect size was small (Table B.5).

**Figure B.7:**
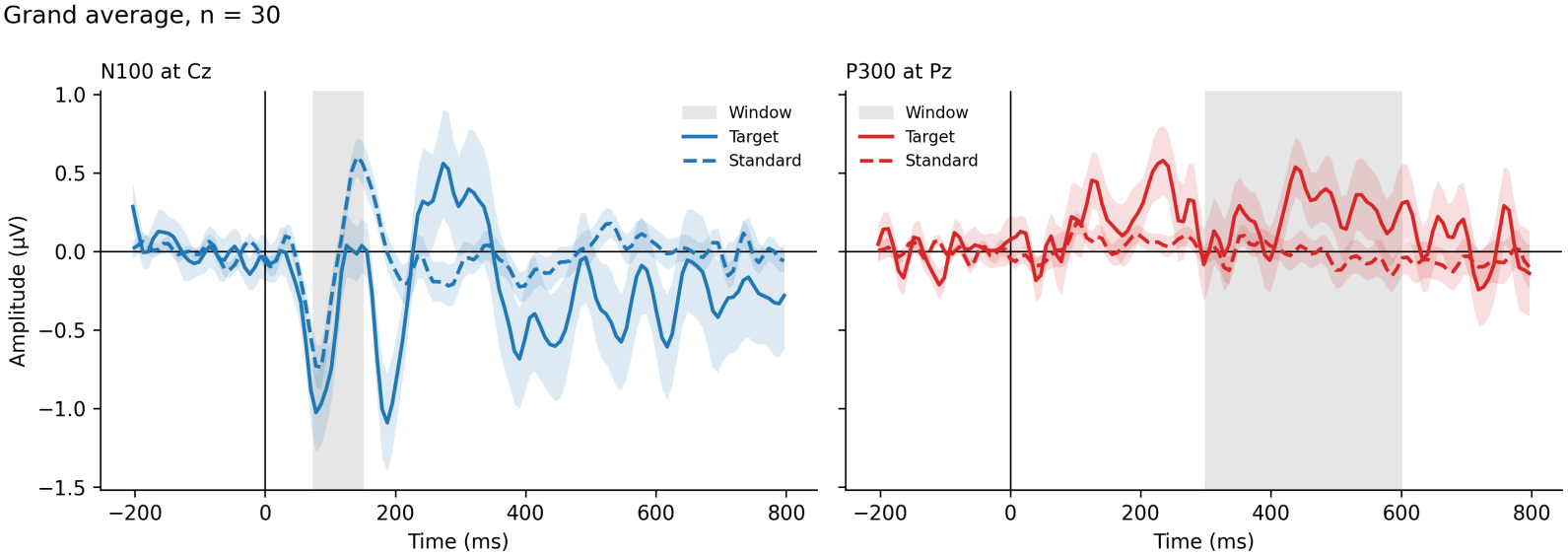
Grand-averaged event-related potentials (*n* = 30) to target (solid lines) and standard (dashed lines) tones for the N100 at Cz (left) and the P300 at Pz (right). Shaded bands indicate ±1 standard error across participants, and grey areas indicate the measurement windows (75–150 ms and 300–600 ms, respectively).

**Table B.4:** Descriptive Statistics of N100 and P300 Amplitude at Each ROI Electrode.

| Component | Condition | *M* | *SD* | *Mdn* | *IQR* |
|---|---|---|---|---|---|
| N100 (Cz) | Target | −0.416 | 0.935 | −0.502 | 0.917 |
|  | Standard | −0.034 | 0.466 | −0.055 | 0.391 |
|  | Difference | −0.382 | 0.895 | −0.318 | 0.917 |
| N100 (Fz) | Target | −1.226 | 1.159 | −1.096 | 1.408 |
|  | Standard | −0.459 | 0.595 | −0.421 | 0.828 |
|  | Difference | −0.767 | 0.881 | −0.855 | 1.268 |
| N100 (F3) | Target | −0.810 | 1.470 | −0.685 | 0.810 |
|  | Standard | −0.284 | 0.689 | −0.254 | 0.675 |
|  | Difference | −0.526 | 1.017 | −0.432 | 0.892 |
| N100 (F4) | Target | −0.668 | 0.948 | −0.632 | 1.067 |
|  | Standard | −0.313 | 0.577 | −0.280 | 0.458 |
|  | Difference | −0.355 | 0.879 | −0.390 | 0.965 |
| P300 (Pz) | Target | 0.228 | 0.785 | 0.119 | 0.894 |
|  | Standard | −0.022 | 0.425 | 0.021 | 0.249 |
|  | Difference | 0.250 | 0.876 | 0.231 | 0.998 |
| P300 (CP3) | Target | −0.072 | 1.143 | 0.128 | 1.219 |
|  | Standard | −0.010 | 0.322 | −0.064 | 0.381 |
|  | Difference | −0.063 | 1.146 | −0.021 | 1.421 |
| P300 (CP4) | Target | 0.032 | 1.210 | 0.251 | 0.726 |
|  | Standard | −0.029 | 0.220 | 0.005 | 0.202 |
|  | Difference | 0.061 | 1.223 | 0.244 | 0.788 |
| P300 (Cz) | Target | −0.266 | 1.553 | −0.003 | 1.433 |
|  | Standard | −0.018 | 0.399 | −0.042 | 0.336 |
|  | Difference | −0.248 | 1.514 | 0.025 | 1.541 |

*Note.* Mean amplitudes (*µ*V) in the N100 (75–150 ms) and P300 (300–600 ms) windows for the whole sample (*n* = 30). Difference = target minus standard. Cz belongs to both ROIs and is reported for each window. *IQR* = interquartile range.

**Table B.5:**
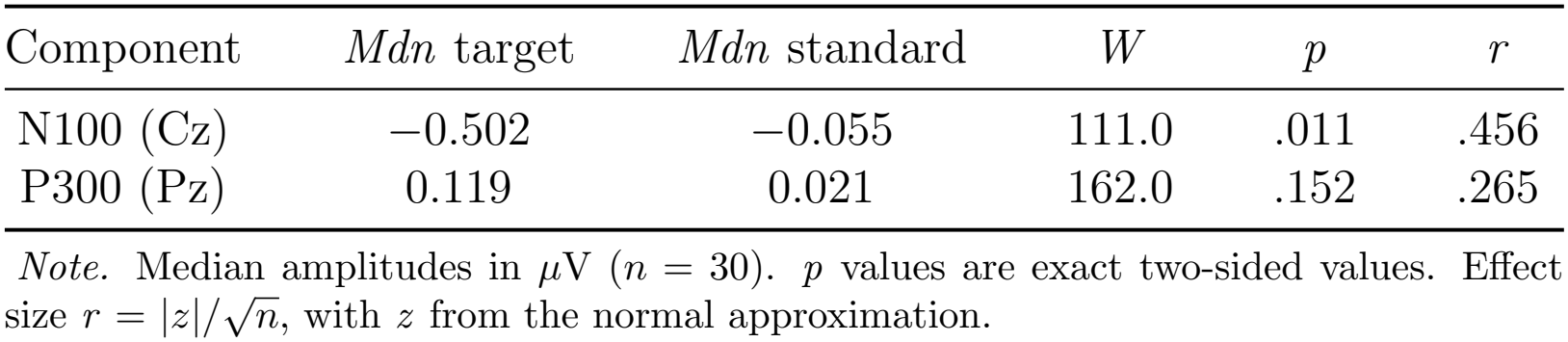
Manipulation Check: Wilcoxon Signed-Rank Tests Comparing Target and Standard Tones.

| Component | *Mdn* target | *Mdn* standard | *W* | *p* | *r* |
|---|---|---|---|---|---|
| N100 (Cz) | −0.502 | −0.055 | 111.0 | .011 | .456 |
| P300 (Pz) | 0.119 | 0.021 | 162.0 | .152 | .265 |

*Note.* Median amplitudes in *µ*V (*n* = 30). *p* values are exact two-sided values. Effect size *r* = \|*z*\|/√*n*, with *z* from the normal approximation.

### Appendix B.2. N100 model with DSO and PTSD scores

To examine whether the association between DSO scores and N100 amplitude was independent of PTSD scores, both scores were entered simultaneously as predictors in a linear mixed model fitted to N100 amplitudes to target tones at each of the four ROI electrodes, `amplitude ∼ DSO_z + PTSD_z + electrode + (1 | participant)`, with electrode as a fixed factor (sum contrasts) and a random intercept for participant. Scores were z-scored, and fixed effects were tested with Type III *F* tests using Satterthwaite degrees of freedom. The two scores were weakly correlated (*r* = .26; variance inflation factor = 1.07), indicating little shared variance between the predictors. Adjusted for PTSD, the DSO estimate remained similar in magnitude and direction to that of the main model (*β* = 0.24 vs. 0.29 *µ*V per SD), although it did not reach significance, and PTSD was not associated with N100 amplitude when adjusted for DSO (Table B.6). Thus, the DSO association was largely preserved after accounting for PTSD.

**Table B.6:** Linear Mixed Model of N100 Amplitude to Target Tones with DSO and PTSD Scores Entered Simultaneously.

| Effect | *β* | *SE* | 95% CI | *F*(*df*) | *p* |
|---|---|---|---|---|---|
| DSO | 0.243 | 0.138 | [−0.027, 0.513] | 3.122 (1, 27) | .089 |
| PTSD | 0.188 | 0.138 | [−0.082, 0.457] | 1.856 (1, 27) | .184 |
| Electrode | – | – | – | 3.572 (3, 87) | .017 |

*Note.* Type III *F* tests with Satterthwaite degrees of freedom (*n* = 30). DSO and PTSD scores were standardised; *β* is the change in amplitude (*µ*V) per 1 SD of each score, adjusted for the other. DSO and PTSD scores were weakly correlated (*r* = .26; variance inflation factor = 1.07).

